# Inequalities Between Families in Survival and Longevity Are Partially Explained by Socioeconomic Position

**DOI:** 10.64898/2026.12.11.26370208

**Authors:** Niels van den Berg, Ingrid K van Dijk, Mar Rodríguez-Girondo, Dorret Boomsma

## Abstract

Socioeconomic inequalities in lifespan and longevity are substantial and cluster within multigenerational families. Yet, the intergenerational dynamic between lifespan, longevity and socioeconomic position (SEP) remains poorly understood. Using two-generational population register data from Statistics Netherlands (N=1,331,995), with up to 28 years of mortality follow-up, we investigated associations of familial lifespan and longevity with offspring SEP, survival, and partner outcomes. To move beyond population-level familial correlations, we quantified lifespan and longevity clustering within families, enabling us to examine how these patterns relate to SEP and survival. First, we compared empirical scores with our recently developed Family Longevity Beta Score (FLBS) and Cox Frailty (CF) score. Both scores showed substantially stronger associations with survival in data with incomplete mortality follow-up and variable family sizes than empirical alternatives. In addition, higher parental and sibling lifespan and longevity scores were associated with greater offspring income and educational attainment. Second, higher individual- and family-level SEP was consistently associated with better survival, with income showing stronger associations than education, particularly in within-family analyses. Associations between sibling lifespan clustering and individual survival were substantially attenuated after accounting for income. Offspring income and education jointly mediated approximately 18% of the association between parental familial lifespan and longevity and offspring survival. Finally, higher familial lifespan and longevity scores were associated with better survival and higher SEP among offspring partners. Overall, these findings reveal a multigenerational and socially embedded pattern of survival and socioeconomic advantage, in which SEP contributes to familial lifespan and longevity inequalities that extend beyond biological relatives.

## Introduction

Life expectancy has increased substantially over the past decades, yet these gains have not been distributed equally across the population^1–5^. This unequal distribution is particularly concerning, as inequalities in length of life represent one of the most fundamental forms of inequality^6^. Socioeconomic inequalities in health and lifespan are substantial and have been documented worldwide^4,5,7,8^. The magnitude of these inequalities is illustrated in the Netherlands where individuals with a low socioeconomic position (SEP) have a life expectancy that is nine years shorter than those with a high SEP and develop their first major health problems approximately 24 years earlier^9^. Importantly, these inequalities extend beyond individuals and cluster within multigenerational families^10–14^. While some families experience healthy survival to advanced ages (longevity), others face recurring patterns of poor health and early mortality^12,15–17^. Although intergenerational associations in both lifespan and longevity and SEP have been extensively studied^18–22^, much less is known about the extent to which socioeconomic inequalities contribute to the resemblance in lifespan and longevity across generations^10–14,23^. Understanding the contribution of SEP to familial resemblance in lifespan and longevity is therefore crucial for explaining how inequalities in length of life persist across generations.

The familial clustering of lifespan is particularly evident at the extremes of the lifespan distribution. For children, studies of the consequences of parental death during childhood have documented elevated mortality risks among offspring, extending from childhood into adulthood^15,16,24,25^. A large Nordic cohort study, for example, observed a 50% higher mortality rate among individuals who lost a parent before age 18 than among those who did not^24^. Studies focusing on the very old showed that parents, siblings, and offspring of long-lived individuals lived longer than first-degree relatives of non-long-lived persons or population controls^10,11,13,26,27^. In our work, we demonstrated a dose–response association between the number of long-lived relatives and individual survival and cardiometabolic disease onset^10,11,26^. SEP likewise exhibits substantial intergenerational persistence and is a strong determinant of differences in lifespan and longevity. Previous research has demonstrated associations between parental SEP and offspring SEP^28,29^ and physical health in midlife^17,30–33^. The extent of this intergenerational persistence is illustrated by a large-scale US study reporting a parent-offspring income rank correlation of approximately 0.34^34^. This underscores the importance of investigating the extent to which inequalities in lifespan and longevity within and between families are driven by differences in SEP.

Previous research investigating whether SEP explains familial resemblance in lifespan and longevity has primarily focused on parental SEP, emphasizing socioeconomic pathways consistent with social causation theory^10,35,36^. Several studies have shown that parental SEP hardly explains the association between parental lifespan or longevity and offspring survival^10,35,36^, suggesting that other mechanisms, including health selection into SEP, may be involved. Research has, for example, established causal links between health shocks, such as severe illness, and both parental and offspring SEP^37–40^ ^41^. Similar effects may be expected for lifespan and longevity, given their close relationship with health: health problems precede mortality, while longevity is associated with a longer period of good health (morbidity compression^42,43^). An explanation for the limited explanatory role of parental SEP may also lie in the reliance on historical populations, which are often necessary to ensure sufficient lifespan follow-up. In these populations, SEP-lifespan associations may have been weaker or even absent^12,44^. Moreover, SEP measurement is often restricted to occupation^45^.

Alternatively, offspring SEP may capture socioeconomic pathways linking longevity across generations that parental SEP does not fully reflect. Beyond these possible explanations based on data and measurement complexities and the explanatory role of parental SEP, several questions remain: 1) whether parental lifespan and longevity are associated with offspring SEP, 2) whether offspring SEP mediates the association between parental lifespan or longevity and offspring survival, 3) whether familial lifespan and longevity patterns are associated with partners’ survival and SEP, and 4) to what extent the lifespan and longevity of family members other than parents influence an individual’s SEP.

To address these questions, it is necessary to quantify familial clustering of lifespan and longevity at the family level using family scores, as such scores allow us to assess the collective contribution of family members rather than focusing on individual relatives separately^46^. Previously, we developed the Longevity Relatives Count (LRC) score which quantifies the number of long-lived relatives within a family^10,27^. However, calculating this score requires complete mortality data of family members. To overcome this limitation, we recently developed the Family Longevity Beta Score (FLBS) and apply a Cox-based Frailty (CF) score^46,47^. Both family scores are model-based and use a family-specific random effect to naturally accommodate living relatives, variable family sizes, and differences in sex and birth cohort. Moreover, additional factors, such as SEP, can be incorporated to quantify their contribution to familial lifespan and longevity clustering. The application of these family-level measures, which have not yet been systematically compared in contemporary data, to large-scale population data therefore offers opportunities to investigate the contribution of SEP to familial lifespan and longevity patterns. For this purpose, we use data from Statistics Netherlands (CBS). By combining multiple registers, we reconstructed two-generation families covering the Dutch population: parents (F1; N=344,356), offspring (F2; N=543,193), and the partners of offspring (F2; N=444,446) were identified, amounting to a total of 1,331,995 individuals. For all family members, we have up to 28 years of longitudinal mortality follow-up, as well as measures of SEP, such as education and income, available at multiple time points.

Using the CBS family data, we apply our novel model-based family scores to quantify the clustering of lifespan, longevity, and SEP within families. We assess the robustness of these scores under varying data conditions by comparing them with each other and alternative scores, and use them to examine whether parental lifespan and longevity are associated with offspring SEP. We then assess associations between income, education, and survival, including within-family analyses. Next, applying mediation analysis, we examine the extent to which SEP mediates the association between parental lifespan or longevity and offspring survival. Finally, we extend the analysis to offspring SEP and partner characteristics to evaluate whether familial survival patterns are reflected in survival and SEP of partners. Throughout our analyses, we focus on survival from midlife onward and exceptional longevity, including centenarians, from a multigenerational perspective.

## Results

### Study population

Two-generation family relationships have been reconstructed from Statistics Netherlands (CBS) data by linking information from the digital Dutch population registers. Parents (F1; N=344,356), offspring (F2; N=543,193), and the partners of the offspring (F2; N=444,446) were identified, amounting to a total of 1,331,995 individuals. Lifecourses of parents, offspring, and partners have been followed in the digital population registers from 1994 until 2022, thereby providing 28 years of mortality follow-up. We required that parents were at least 72 years old in 1994 (range: 72-114 years) so that their survival status was known until age 100 and up; a selection that was required to avoid right censoring bias due to non-extinct birth cohorts when comparing family scores. Of the 344,356 parents, 342,947 (>99%) had died by 2022. The offspring were born between 1902 and 2013. Out of the 543,193 offspring, 446,506 (82%) had available income data in 2021, which is comparable to their partners, for whom 2021 income data was available for 371,249 (84%) individuals. A larger number of offspring had income data available in 2011 (N=499,181; 92%) and 139,000 (26%) offspring had available data on highest educational attainment, which is comparable to their partners, of whom 113,098 (25%) had such data available (Table 1 and Supplementary Figure 1).

**Table 1:** Study overview.

|  | **Parents F1** | **Offspring F2** | **Partners F2** |
|---|---|---|---|
| Number, N | 344,356 | 543,193 | 444,446 |
| Deceased, N (%) | 342,947 (>99) | 96,668 (18) | 89,092 (20) |
| Female, N (%) | 172,178 (50) | 266,037 (49) | 224,423 (50) |
| Range birth years | 1890-1922 | 1902-2013 | 1904-2015 |

### Model-based scores outperform empirical scores in complex data

Most empirical scores that quantify familial clustering of lifespan and longevity require complete mortality data^46,48^, and those that include living relatives do so through ad hoc corrections^48,49^. Model-based scores address this by estimating a family-level random effect, which naturally accommodates living relatives and variable family sizes^50^. We consider two such scores: (1) the Family Longevity Beta Score (FLBS; with (1.1) and without threshold (1.2)), which we developed based on a beta regression mixed model for survival percentiles^46^, and (2) the Cox Frailty (CF) score, derived from a Cox regression model with a family-level random effect (shared frailty) and adjusted for sex and birth year. We compare these with two empirical scores, (3) the LRC score^27^ and (4) the Mean Survival Percentile (MSP) score (see Methods for details). Two variants of the first score and three alternative scores were considered, amounting to five scores in total.

To evaluate the association of each score with mortality incidence, we examined two scenarios. First, all scores were constructed in the parental (F1) generation, reflecting a clean data scenario. Subsequently, the scores were z-scaled, and tested for their association with mortality risk in the offspring (F2) generation. In this setting, there was no variation in family size, complete mortality data were available, and all individuals were deceased or had reached age 100 so that there was no right censoring. Second, in the complex data scenario, one random sibling per sibship was selected in the offspring generation, scores were then constructed based on the remaining siblings, and their association with mortality risk was assessed in the selected sibling. Here, family size varies substantially (between 2–20), mortality data were incomplete, and only 20% of individuals were deceased. Analyses were conducted using Cox regression with robust standard errors to adjust for sibling similarities.

Figure 1, Panel A, shows that in the clean data setting all scores performed similarly in their association with time to death in the offspring generation. The LRC score exhibits the weakest effect (HR=0.880: 95%CI=0.874-0.886), whereas the FLBS shows the strongest effect, with a hazard ratio (HR) of 0.845 (95%CI=0.839-0.851). This HR indicates that each standard deviation (SD) increase in FLBS corresponds to a 15.5% reduction in yearly mortality risk; hereafter, we refer to this as a 15.5% survival advantage. When comparing the offspring of the longest-lived (one or two parents in top 10% survivors) to the cohort-average survivors (no parents among top 10% survivors), we observed that offspring have a 17.8% (HR=0.822: 95%CI=0.810-0.834) and 32% (HR=0.680: 95%CI=0.664-0.696) survival advantage, respectively. In contrast, this is 37.1% (HR=0.629: 95%CI=0.615-0.643), 20.6% (HR=0.794: 95%CI=0.777-0.811), and 14% (HR=0.860: 95%CI=0.842-0.896) when comparing the highest, medium and low quintile of the FLBS to the lowest quintile (Supplementary Table 1). Supplementary Figure 2 shows that the difference between the highest and lowest quintile of the FLBS translates to a 3.3-year difference in median survival.

**Figure 1:**
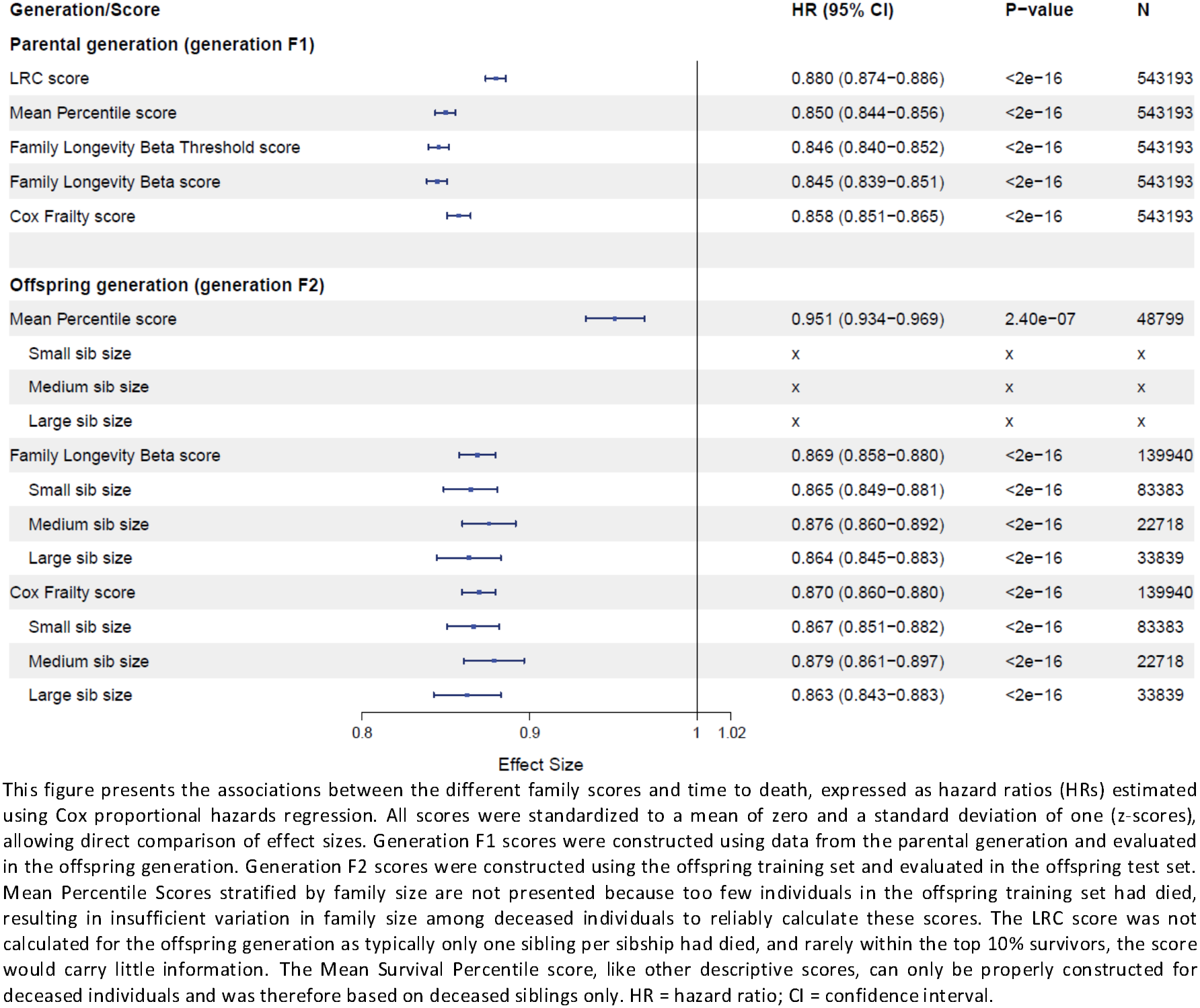
Score comparison in clean and complex data. This figure presents the associations between the different family scores and time to death, expressed as hazard ratios (HRs) estimated using Cox proportional hazards regression. All scores were standardized to a mean of zero and a standard deviation of one (z-scores), allowing direct comparison of effect sizes. Generation F1 scores were constructed using data from the parental generation and evaluated in the offspring generation. Generation F2 scores were constructed using the offspring training set and evaluated in the offspring test set. Mean Percentile Scores stratified by family size are not presented because too few individuals in the offspring training set had died, resulting in insufficient variation in family size among deceased individuals to reliably calculate these scores. The LRC score was not calculated for the offspring generation as typically only one sibling per sibship had died, and rarely within the top 10% survivors, the score would carry little information. The Mean Survival Percentile score, like other descriptive scores, can only be properly constructed for deceased individuals and was therefore based on deceased siblings only. HR = hazard ratio; CI = confidence interval.

Figure 1, Panel B, in contrast, indicates substantial differences between the Family Longevity Beta score, Cox Frailty score, and Mean Survival Percentile score in the complex data scenario. The MSP score shows the weakest association with survival of the randomly selected offspring sibling (HR=0.951: 95%CI=0.934-0.969). By contrast, the model-based FLBS and CF scores demonstrate survival advantages nearly as strong as in the clean data setting, with hazard ratios of 0.869 (95%CI=0.858-0.880) and 0.870 (95%CI=0.860-0.880), respectively, compared to 0.845 (95%CI=0.839-0.851) and 0.858 (95%CI =0.851-0.865) in the clean setting. In addition, the model-based FLBS and CF scores appear robust to variation in family size, as reflected by hazard ratios of nearly identical magnitude across small to large sibship sizes. When comparing the extremes it can be observed that those in the highest quintile of the Mean Survival Percentile score have an 8.9% (HR=0.911: 95%CI=0.877-0.945) survival advantage while the effect is not statistically significant anymore for the medium (HR=1.009: 95%CI=0.970-1.105) and low (HR=1.036: 95%CI=0.970-1.106) quintile compared to the lowest quintile. In contrast, this is 32% (HR=0.680: 95%CI=0.657-0.706), 20.4% (HR=0.796: 95%CI=0.776-0.828), and 16.1% (HR=0.839: 95%CI=0.808-0.871) when comparing the highest, medium and low quintile of the FLBS to the lowest quintile (Supplementary Table 1). Supplementary Figure 2 shows that the difference between the highest and lowest quintile of the FLBS translates to a 2.6 year difference in median survival.

### Income Shows a Stronger Association with Survival than Education

We examined the well-established association between own socioeconomic position (SEP), defined by income and highest attained educational level, and survival and longevity. First, using register data, we analyzed the longitudinal link between income in 2011 and survival up to 2022. Second, we compared within-sibling (family) analyses to between-sibling (general population) analyses in order to account for unobserved confounding between families, following previous research^51–54^. Third, we assessed whether the SEP of siblings contributes to an individual’s own survival. For this purpose, we constructed sibship-level SEP scores for income and education based on the earlier sampling approach, in which one random sibling per sibship is selected for analysis while the remaining siblings are used to derive the sibship score. These scores were constructed using a linear mixed-model with a Gaussian random effect. Fourth, we examined whether individuals aged 90+ and 100+ have higher SEP compared to those who do not reach these ages.

Figure 2 and Supplementary Table 2 show that each standard deviation increase in own income is associated with a 31.6% survival advantage in the offspring generation (HR=0.684 (95%CI =0.632-0.741)), whereas for educational level this advantage is 26.7% (HR=0.733 (95%CI =0.675-0.795)). Panel C presents the independent effects of income and education estimated within the same model and shows that income has a stronger association with survival than education (HR_income_=0.737: 95%CI=0.661-0.821 and HR_education_=0.800: 95%CI=0.731-0.877). When SEP is analyzed within families rather than between families, it is observed that each standard deviation increase in income is associated with a 26% survival advantage in the offspring. The advantage of this analysis is that siblings share the same social context, thereby allowing the model to account for unobserved differences between sibships. The within-family effect of educational level is no longer statistically significant. In addition, each standard deviation increase in sibling SEP score is associated with a 13.2% (HR=0.867 (95%CI=0.859-0.875)) and 11.3% (HR=0.887 (95%CI=0.878-0.896)) increase in own survival for income and educational level, respectively.

**Figure 2:**
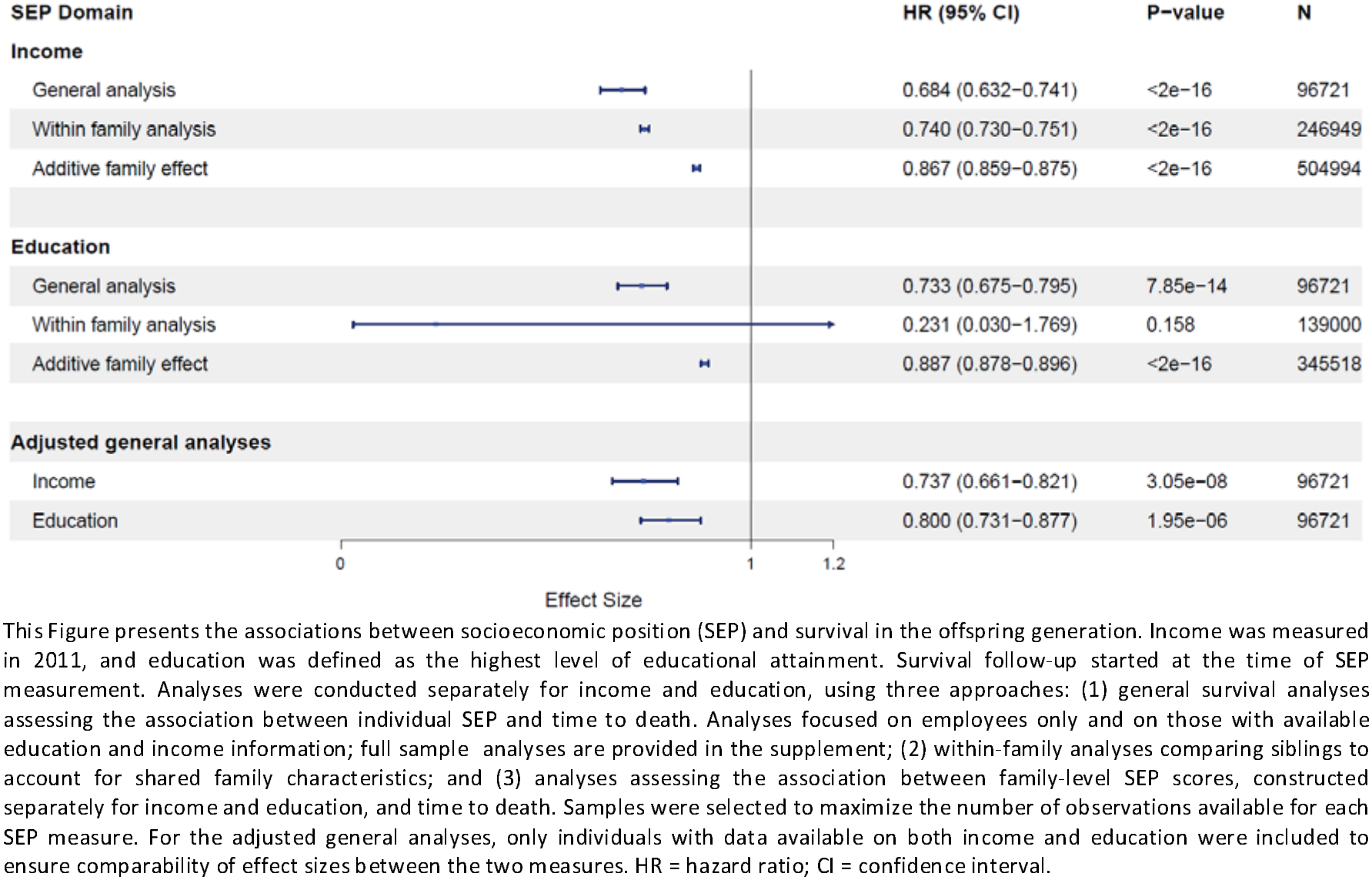
Offspring Socioeconomic position and survival. This Figure presents the associations between socioeconomic position (SEP) and survival in the offspring generation. Income was measured in 2011, and education was defined as the highest level of educational attainment. Survival follow-up started at the time of SEP measurement. Analyses were conducted separately for income and education, using three approaches: (1) general survival analyses assessing the association between individual SEP and time to death. Analyses focused on employees only and on those with available education and income information; full sample analyses are provided in the supplement; (2) within-family analyses comparing siblings to account for shared family characteristics; and (3) analyses assessing the association between family-level SEP scores, constructed separately for income and education, and time to death. Samples were selected to maximize the number of observations available for each SEP measure. For the adjusted general analyses, only individuals with data available on both income and education were included to ensure comparability of effect sizes between the two measures. HR = hazard ratio; CI = confidence interval.

Supplementary Table 3 presents sex-specific associations of highest attained educational level and income in 2011 with survival. Among men, each standard deviation (SD) increase in educational attainment was associated with an 18.5% survival advantage (HR=0.815: 95% CI=0.757–0.877), compared with 23.6% among women (HR=0.764: 95% CI=0.692–0.844). However, the difference between men and women was not statistically significant (P=0.472). For income, each SD increase was associated with a 28.9% survival advantage among men, compared with 5.7% among women. This sex difference was statistically significant (P <2×10⁻¹⁶). A sensitivity analysis restricted to women born after 1950 showed a stronger association between income and survival (HR=0.882: 95% CI=0.860–0.905).

Figure 3 and Supplementary Table 4 show that individuals aged 90+ annually receive, on average, 10,980 (95%CI=10,826-11,125) euros more in pension-related income than retired individuals who do not reach age 90, <u>and rank 9.158 percentage points higher in the income distribution</u>.. This effect is more pronounced among centenarians, who annually received 12,360 (11,552-13,160) euros more in pension-related income than those who do not reach age 100 and rank 10.590 percentage points higher in the income distribution.

**Figure 3:**
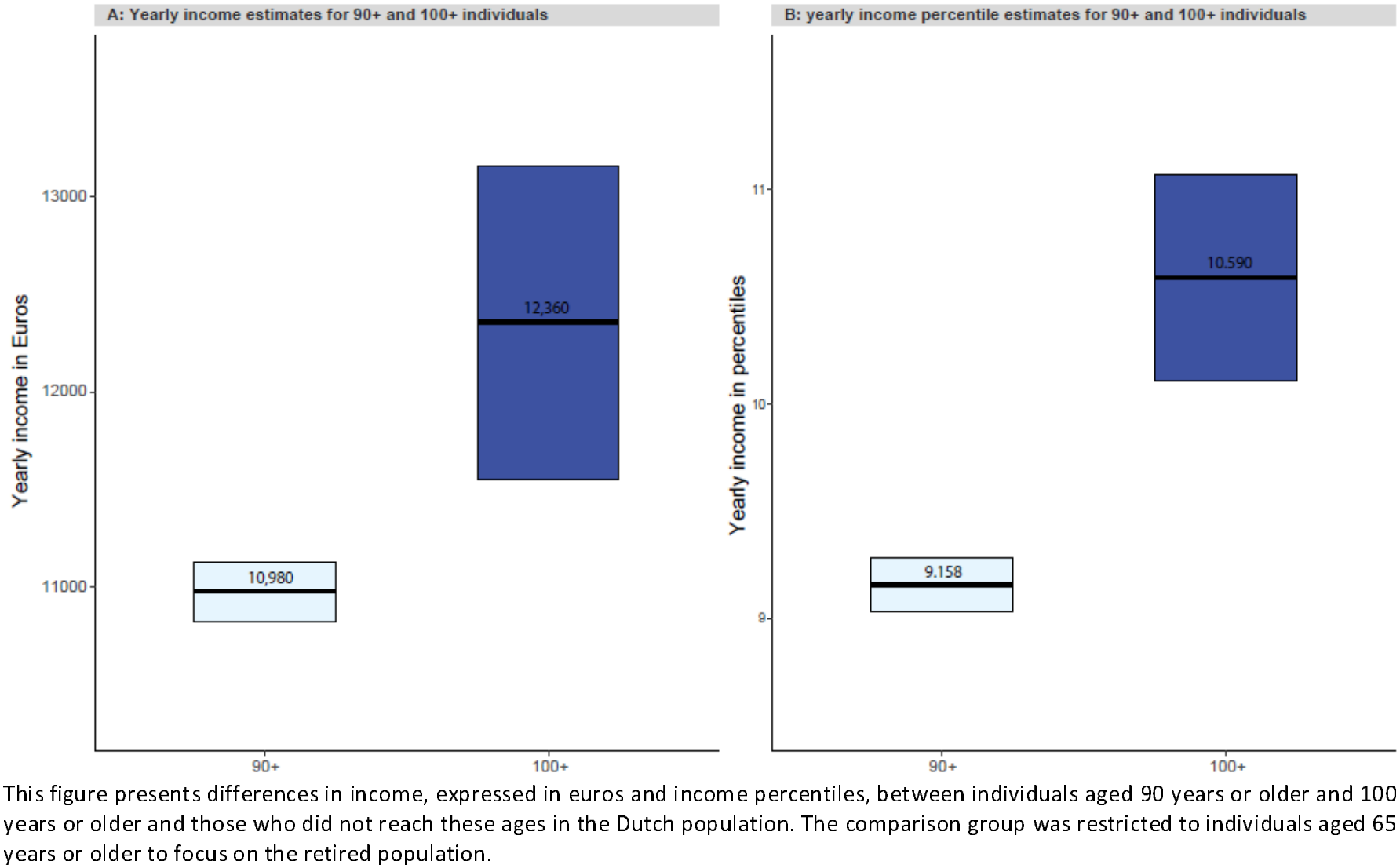
Longevity and socioeconomic status. This figure presents differences in income, expressed in euros and income percentiles, between individuals aged 90 years or older and 100 years or older and those who did not reach these ages in the Dutch population. The comparison group was restricted to individuals aged 65 years or older to focus on the retired population.

### Familial lifespan and longevity shape offspring survival, partly through socioeconomic pathways

Next, we examined the extent to which the socioeconomic position of the offspring is influenced by belonging to a family in which parents and siblings increasingly attain longer lifespans. Because the FLBS and CF scores performed similarly in both the clean and complex data scenarios, we selected the computationally more efficient CF score for the subsequent analyses, following the initial comparisons of the different family scores. Next, we assessed the extent to which lifespan and longevity clustering among siblings was associated with individual survival, and to what degree this relationship was explained by the co-clustering of SEP. Finally, we implemented mediation analysis to evaluate the extent to which the effect of parental lifespan and longevity on offspring survival was mediated by the socioeconomic position of the offspring.

Figure 4, Panels A-B, show that increasing clustering of parental lifespan as well as longevity is associated with offspring SEP. All three scores yielded statistically significant effects, and, consistent with previous analyses, the FLBS and CF scores showed the strongest associations. With each SD increase in the parental CF score, offspring had a 0.495 (95%CI=0.467-0.522) higher educational level, compared to 0.464 (95%CI=0.436-0.492) and 0.365 (95%CI=0.336-0.394) for the FLBS and LRC scores, respectively. For income, each SD increase in the CF score was associated with 1240 euros higher gross annual income in the offspring, compared to 1565 euros (95%CI=1465-1665) and 1314 euros (95%CI=1214-1412) for the FLBS and LRC scores. When comparing the extremes, we observed that offspring in the lower CF score quintile had a 0.380 (95%CI=0.219-0.397) higher educational level relative to the lowest quintile, whereas this was 1.381 (95%CI=1.294-1.468) for the highest compared to the lowest quintile. For income, the corresponding differences were 1157 (95%CI=844-1469) euros and 3773 (95%CI=3465-4080) euros for the lower and highest CF score quintiles relative to the lowest quintile (Supplementary Table 4). In addition, we observed that an SD increase in the CF and FLBS scores of siblings was associated with a 0.143 (95%CI=0.092-0.195) and 0.202 (95%CI=0.152-0.252) higher educational level, and with 501.6 (95%CI=330.1-673.1) and 659.4 (95%CI=487.2-831.4) euros higher annual income, respectively (Figure 4, Panels C and D).

**Figure 4:**
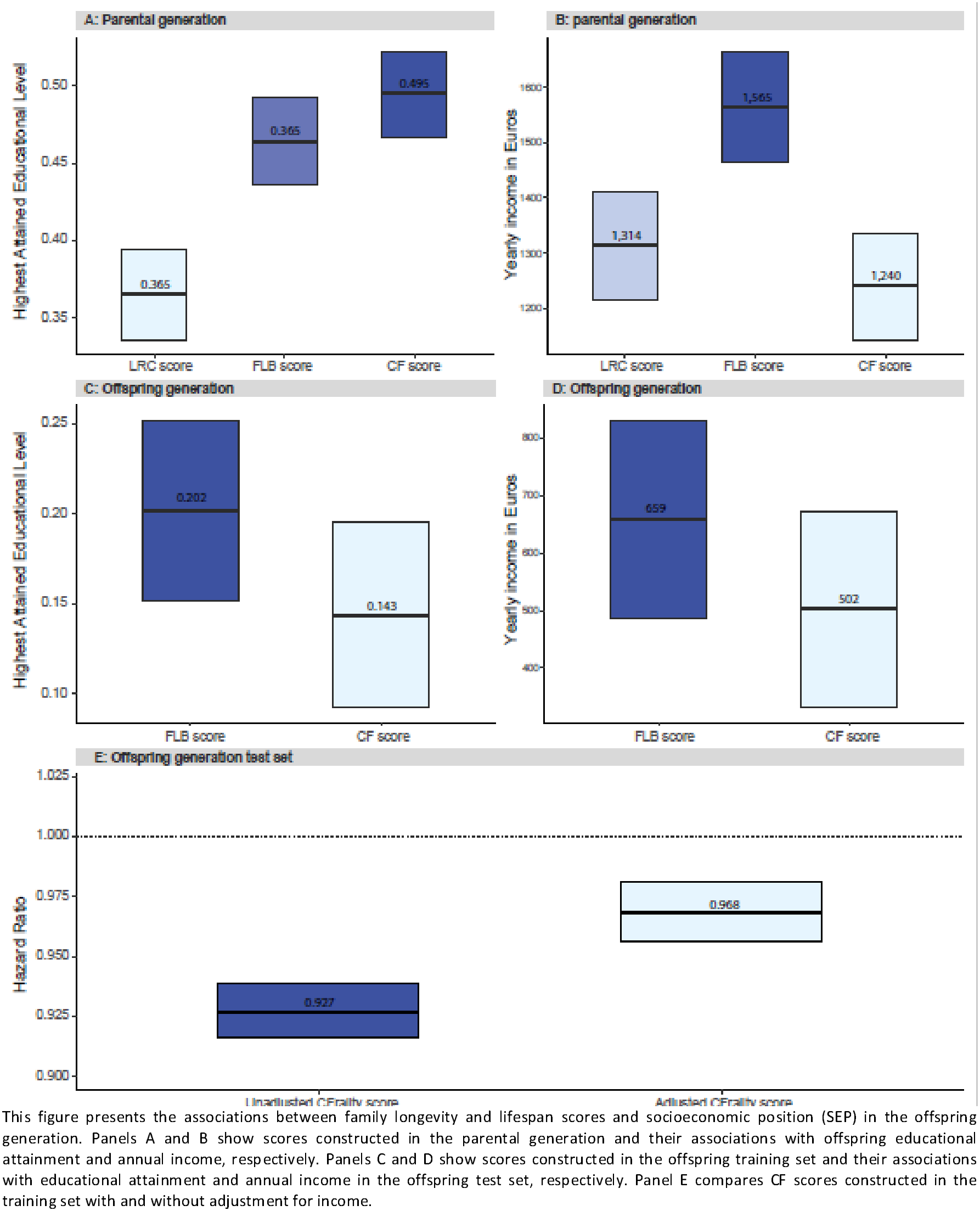
Link between family longevity and lifespan scores and offspring socioeconomic position. This figure presents the associations between family longevity and lifespan scores and socioeconomic position (SEP) in the offspring generation. Panels A and B show scores constructed in the parental generation and their associations with offspring educational attainment and annual income, respectively. Panels C and D show scores constructed in the offspring training set and their associations with educational attainment and annual income in the offspring test set, respectively. Panel E compares CF scores constructed in the training set with and without adjustment for income.

Supplementary Table 4 further shows sensitivity analyses indicating that the results are robust to different analytical approaches, including linear and ordinal regression, as well as to different methods of obtaining normal distributions, such as log and rank inverse normal (RIN) transformation.

Supplementary Table 5 presents sex-specific associations of the parental CF score with offspring income in 2021 and highest educational attainment. Among men, each standard deviation (SD) increase in the CF score was associated with a 0.096 SD increase in educational attainment (β=0.096; 95% CI=0.089–0.103), compared with 0.103 SD among women (β=0.103; 95% CI=0.096–0.110). This sex difference was not statistically significant (P=0.096). For income, each SD increase in the CF score was associated with a 0.058 (β= 0.058; 95%CI=0.053-0.062) SD increase in annual income among men, compared with 0.043 (β=0.043; 95%CI=0.039-0.048) SD among women. This difference was statistically significant (P=3.31×10⁻⁸), but disappeared when restricting the analysis to the working population (P=0.299).

Figure 4, Panel E, shows that each SD increase in the train-group sibling CF score was associated with a 7.3% survival advantage in the test-group offspring (HR=0.927: 95%CI=0.916-0.939). When the sibling CF score was adjusted for income, this effect was reduced to a 3.2% survival advantage (HR=0.968: 95%CI=0.956-0.981). Using the delta method, we estimated that 58.2% (1 − ln(0.968)/ln(0.927) = 0.571) of the association between the CF score and individual survival was explained by the co-clustering of income^26^. Comparing the two scores (CF_Original_ and CF_SEPadjusted_) yields a Pearson correlation of 0.78 and an R2 of 0.61, indicating that the two scores share 61% of their variance. Hence, approximately 39% of the variation in CF_SEPadjusted_ is not shared with the CF_Original_ score, suggesting that SEP accounts for a substantial portion of the family clustering captured by the original CF score (Supplementary Figure 3).

Mediation analysis was conducted using all offspring who had both income and highest education data available (Table 2 and Supplementary Table 6). Results indicated that the effect of familial lifespan on offspring survival is partly mediated by offspring income, with estimates ranging from 7.48% to 8.66%, depending on the statistical approach used. Cox-type survival models are commonly used but may be affected by non-collapsibility^55–58^. For this reason, we first apply Cox survival analysis and validated our results via accelerated failure time (AFT) model-based counterfactual causal mediation analysis, which is not affected by potential non-collapsibility issues. Applying these two approaches, education emerges as a substantially stronger mediator, with mediation percentages between 15.89% and 17.5%. When both education and income are included simultaneously in the mediation model, the total mediated effect increases to between 17.52% and 18.60%. The remaining direct effect of the CF score is 0.890 (HR=0.890: 95%CI=0.843-0.939), indicating that each SD increase in the CF score is associated with an 11% increase in offspring survival as compared to 13.2% (HR=0.868: 95%CI=0.822-0.916) when not considering mediators.

**Table 2.** Mediation of familial lifespan by socioeconomic status.

| **Measurement** | **HR (95%CI )** | **P-value** | **HR (95%CI )** | **P-value** | **N** |
|---|---|---|---|---|---|
|  | Model 1 |  | Model 2 |  |  |
| Cox Frailty score | 0.868 (0.822-0.916) | 2.82e-07 | 0.877 (0.831-0.926) | 1.66e-06 | 138,381 |
| Yearly Income (EUR) |  |  | 0.763 (0.721-0.809) | <2e-16 | 138,381 |
| Education |  |  |  |  | 138,381 |
| Beta Change (%) |  |  | 7.650 |  |  |
|  | Model 3 |  | Model 4 |  |  |
| Cox Frailty score | 0.888 (0.840-0.937) | 1.86e-05 | 0.890 (0.843-0.939) | 2.04e-05 | 138,381 |
| Yearly Income (EUR) |  |  | 0.811 (0.800-0.906) | 2.52e-10 | 138,381 |
| Education | 0.804 (0.758-0.853) | 3.64e-13 | 0.851 (0.760-0.866) | 3.94e-07 | 138,381 |
| Beta Change (%) | 17.190 |  | 18.600 |  |  |

This table presents the mediation analysis using the hazard ratio (HR) difference method based on Cox proportional hazards models. Mediators were added sequentially to the statistical models. To triangulate the findings, a counterfactual-based mediation analysis using parametric survival models was also performed. HR = hazard ratio; CI = confidence interval.

### Partners resemble the socioeconomic and lifespan patterns of the families they marry into

Finally, we examined whether the partners of the offspring exhibit higher SEP when the offspring originate from families in which parents increasingly attain healthy lifespans, as measured by the CF score. Figure 5 and Supplementary Table 7 showed that each SD increase in the CF score is associated with a 5% survival advantage among partners (HR=0.950: 95%CI =0.944-0.957). The difference between the highest and lowest CF score quintile is 0.862 (95%CI=0.844-0.880), corresponding to a 13.8% survival advantage and translating into a 3.2-year difference in median survival (Supplementary Figure 4).

**Figure 5:**
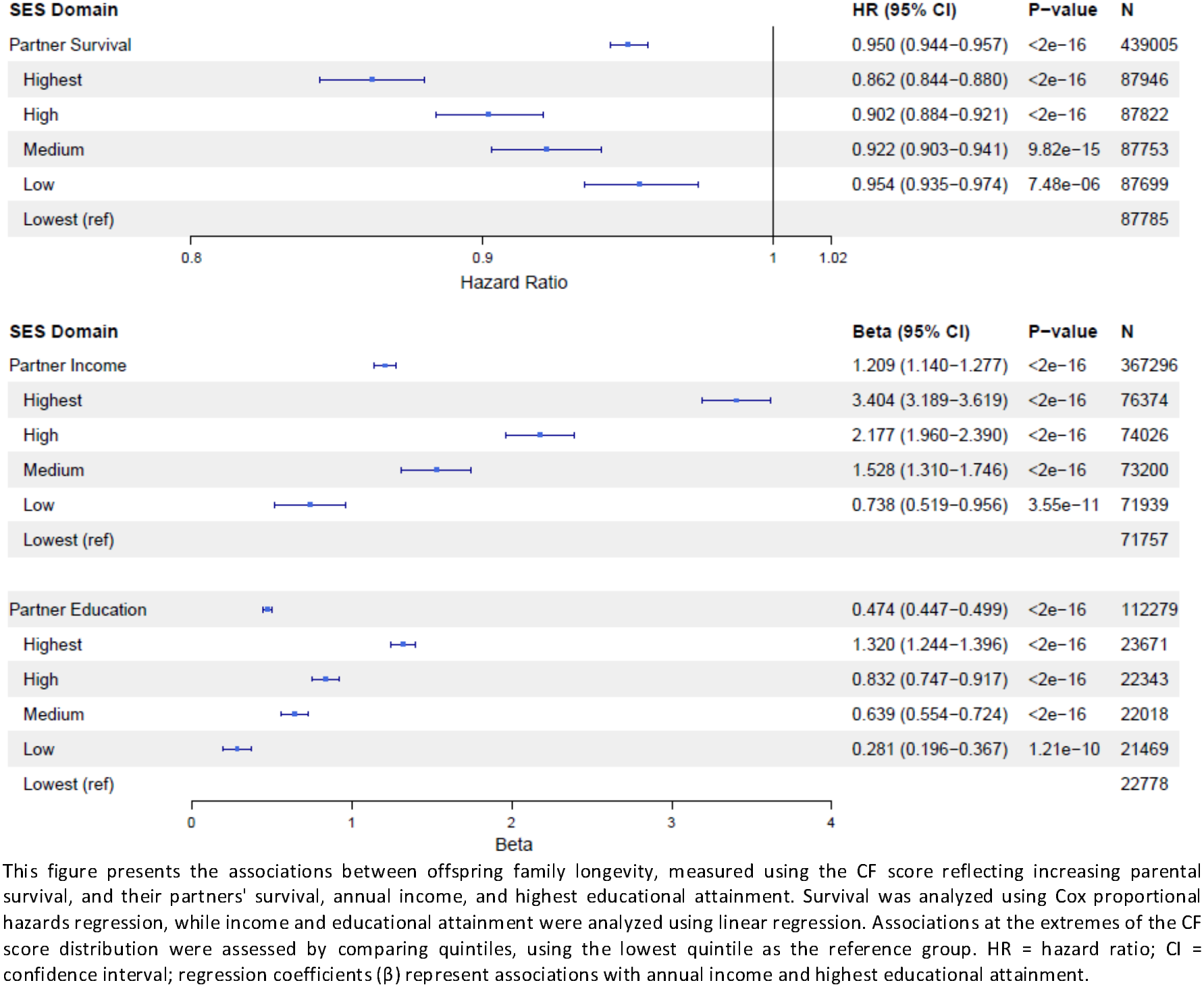
Offspring and partner socioeconomic and survival resemblance. This figure presents the associations between offspring family longevity, measured using the CF score reflecting increasing parental survival, and their partners’ survival, annual income, and highest educational attainment. Survival was analyzed using Cox proportional hazards regression, while income and educational attainment were analyzed using linear regression. Associations at the extremes of the CF score distribution were assessed by comparing quintiles, using the lowest quintile as the reference group. HR = hazard ratio; CI = confidence interval; regression coefficients (β) represent associations with annual income and highest educational attainment.

In addition to the observed association with partner survival, higher familial CF scores were also associated with higher SEP among partners. We observed that each SD increase in the CF score was associated with a 1.209 percentage-point (95%CI=1.140–1.277 percentage points) increase in partners’ income percentile rank and with a difference of 3.404% percentage points (95%CI=3.189–3.619 percentage points) between the highest and lowest CF score quintiles. In addition, each SD increase in the CF score was associated with a 0.474 (95%CI=0.447-0.499) increase in highest attained educational level, rising to 1.320 (95%CI=1.244-1.396) when comparing the highest to the lowest CF score quintile (Figure 5 and Supplementary Table 7).

## Discussion

Socioeconomic inequalities in lifespan and longevity are substantial and extend beyond individuals, clustering within multigenerational families^1–5^ ^10–14^. Yet the extent to which SEP contributes to familial resemblance in lifespan and longevity remains poorly understood. Here, we used two-generational population register data from Statistics Netherlands (CBS; N=1,331,995) to examine how familial lifespan and longevity patterns are associated with offspring SEP and survival, the extent to which SEP mediates intergenerational survival associations, and whether these patterns extend to partners. We report that higher individual- and family-level SEP was consistently associated with better survival. Income showed a stronger association with survival than education, particularly in within-family analyses. Higher parental and sibling lifespan and longevity scores were also associated with higher income and educational attainment among offspring and siblings, respectively. Moreover, the association between sibling lifespan clustering and individual survival was substantially attenuated after accounting for income. The association between parental lifespan clustering and offspring survival was partially explained by offspring SEP, with education being a stronger mediator than income. Together, education and income accounted for about one-fifth (18%) of the total effect. Finally, higher parental familial survival scores were associated with better survival and higher SEP among offspring partners, suggesting that familial clustering of lifespan and socioeconomic position extends beyond biological relatives and may reflect mechanisms of resource exchange or assortative mating. Overall, the findings point to a multigenerational and socially embedded pattern of familial survival and socioeconomic advantage, in which SEP strongly contributes to the intergenerational clustering of lifespan and longevity.

Previous research has primarily focused on direct relationships between SEP, survival, and longevity^21,59–64^, often examining individuals within a single generation despite evidence that SEP and lifespan strongly cluster in multigenerational families^10–14^. We adopted an integrated approach examining multigenerational families and offspring partners across two generations, following family members over 28 years. This allowed us to examine differences both between and within families and whether familial socioeconomic and survival patterns extend beyond biological relatives. We observed that socioeconomic and survival advantages cluster within families, revealing a familial dimension of inequality that individual-level analyses may overlook. This segregation appears to reflect both the clustering of socioeconomic position (SEP) and the clustering of lifespan and longevity within families, suggesting that families contribute to the reproduction of social inequalities in the contemporary Netherlands, beyond socioeconomic and survival differences between individuals. Importantly, these patterns were also reflected in the survival and SEP of offspring partners, suggesting that familial inequalities extend beyond biological relatives. Together, these findings suggest that understanding socioeconomic inequalities in lifespan and longevity requires looking beyond individuals to the broader multigenerational family context in which socioeconomic and survival advantages are concentrated.

Our approach also provides a methodological advance for studying familial lifespan and longevity. We observed that model-based measures, particularly the Family Longevity Beta Score (FLBS) and Cox Frailty (CF) score, showed substantially stronger associations with offspring and sibling survival than empirical measures in complex data with variable family sizes and incomplete mortality follow-up, including living individuals. We therefore recommend model-based approaches for future studies using contemporary population registers, where mortality follow-up is often incomplete.

In this study, we focused on familial clustering of lifespan and its extremes. Previous research has shown that familial longevity is also associated with better health^11,12^. For example, we previously observed a difference of more than ten years in the age at onset of cardiometabolic disease between individuals with high and low familial longevity scores^11^. In this study, we observed that these family scores were also associated with socioeconomic outcomes. Together, these findings extend previous research on the interconnected relationships between SEP, health, and lifespan^10–12,28,29,35,41^ and highlight the importance of investigating how these three dimensions jointly cluster across generations.

Our findings showed that parental lifespan and longevity are associated with offspring socioeconomic position (SEP), and that the association between parental and offspring lifespan is partly explained by offspring SEP. These findings point to several, potentially interconnected, pathways through which socioeconomic conditions and survival are linked across generations. One possible pathway involves parental SEP shaping parental lifespan and longevity, which in turn may influence offspring SEP and ultimately their survival chances. Parental lifespan and longevity may also be linked to offspring outcomes through the continued presence and support of parents. For example, early parental death is associated with adverse socioeconomic outcomes among offspring, whereas parental longevity, which is typically accompanied by a longer period of good health^11^, may allow parents to provide care and resources over a longer period, including childcare support for grandchildren, potentially contributing to more favorable socioeconomic outcomes among offspring^65,66^. Together, these mechanisms suggest that parental lifespan and longevity may play an important role in the intergenerational transmission of socioeconomic and survival inequalities. The precise pathways linking parental lifespan and longevity, offspring SEP, and offspring survival, however, remain to be further investigated.

Previous research, including our own, has found limited evidence that socioeconomic factors explain the association between parental lifespan and offspring survival, including when using family-level longevity scores^10–12,35^. One possible explanation is that genetic factors contribute to familial resemblance in lifespan and longevity, although SEP itself is also partly influenced by genetic factors^10,13,67^. Another possible explanation relates to the reliance on historical family data, in which SEP measurement is often restricted to occupation and socioeconomic differences in lifespan may have been weaker or absent^12,44,45^. Although contemporary population registers provide more comprehensive SEP measures, studying survival across generations remains challenging because of the long follow-up periods required. Using contemporary Dutch register data, we found that offspring income and educational attainment jointly mediated approximately 18% of the association between parental lifespan and offspring survival. These findings suggest that offspring SEP plays a more substantial role in intergenerational survival associations than previously established while highlighting the need for future research to disentangle the interrelated sociogenetic mechanisms underlying familial resemblance in lifespan and longevity.

We observed that a higher familial clustering score for health and lifespan, as measured by the CF score, was associated with better socioeconomic outcomes among partners who join these families through partnership or marriage. This finding suggests that the observed intergenerational effects of SEP and lifespan are not simply the result of biological transmission. This finding is consistent with recent research on partners who marry into long-lived families^68,69^ and with our own research, which has produced mixed findings^10,27^. For example, in historical data, we observed that partners of long-lived families in the province of Zeeland in the Netherlands had a survival advantage, whereas this was not the case in Utah, USA^10^. One explanation for this likely lies in the pool of potential partners. Zeeland was a region of out-migration, where many people moved away. The group that remained was therefore likely to have been more homogeneous than average^10^. Utah, by contrast, was a region of in-migration, which likely resulted in greater diversity in the pool of potential partners^10^.

Previous research has shown that genes may play an important role in explaining partner similarities^70–72^. This genetic contribution is also relevant at the family level, as partners introduce new genetic variation into a family. In addition to genetics, the exchange of socioeconomic resources and health behaviors likely plays an important role^73^. For example, resource exchange theory describes how partners can make use of each other’s resources, such as financial resources, but also social resources such as family and broader social networks. Social control and social contagion theory describe how partners exert conscious or unconscious pressure on each other’s health behaviors, such as smoking, drinking, and physical activity^74^. An alternative explanation is provided by assortative mating theory, which describes a “like seeks like” principle, whereby the premise is that partners already resemble each other more than average with regard to health and life expectancy before they meet^72,75^. However, limited causal research has sofar been conducted, particularly research that simultaneously takes assortative mating into account, making it difficult to draw decisive conclusions about the underlying mechanisms.

SEP is an umbrella term encompassing multiple dimensions^76^. Accordingly, several frameworks have been developed to operationalize SEP. One of the most widely used frameworks is the World Health Organization’s “social determinants of health framework”^21^. This framework distinguishes between 1) fundamental socioeconomic determinants, such as income, education, wealth, and occupation, which have been associated with health outcomes across multiple social contexts for over 100 years, and 2) intermediary determinants, such as literacy, access to healthcare, social networks, and the physical living environment. In practice, the fundamental determinants, in particular, are often used interchangeably under the umbrella term SEP, even though, in addition to a shared component, each also has a unique component^77^. In this study, we focused on income and education and did not have access to information on wealth and occupation. Future research will therefore need to determine whether these indicators show the same effects as income and education. In addition, further mechanistic research is needed into the social pathways through which SEP, health, and parental lifespan influence these same factors over the lifecourse of children.

Because parents were selected from birth cohorts old enough to have reached age 100 by the end of follow-up, we included a relatively large group of individuals aged over 60. This represents an important strength of our study, as few studies have 28 years of follow-up data for individuals in this age group or the ability to examine the entire population of individuals reaching ages 90 and 100 within a country. However, this may also have a disadvantage, as a relatively large proportion of this group is no longer part of the working population and receives income from pensions and AOW (Dutch legislation that ensures all retired persons have a basic income). We therefore conducted analyses using both income from employment and total income, and obtained comparable results. This suggests that retirement income reflects income during the working years, consistent with previous research^78–80^. However, this relationship may differ between men and women, particularly in older birth cohorts.

Beyond differences in how income reflects socioeconomic position, income data were less frequently available for women, particularly in older birth cohorts where paid employment among women was less common^81^. Legislative changes in 1955 and 1976 allowed women to continue working after marriage and having children^82^. Consistent with these historical differences, associations of income with survival and of parental lifespan and longevity with offspring income were weaker among women. These differences diminished among women born in or after 1950 and, for the latter associations, disappeared when restricting analyses to the working population. In contrast, no statistically significant sex differences were observed in associations involving education, either with survival or parental lifespan and longevity, potentially reflecting women’s access to higher education since 1871. Similarly, previous Dutch studies found no sex differences in the intergenerational transmission of healthy lifespan or in offspring survival^10,11,27^. Together, these findings suggest that sex differences are primarily observed in income-related associations rather than those involving education or familial resemblance in lifespan and survival.

One of the strongest aspects of this study is the integrated examination of SEP and lifespan across parents and children, siblings, and partners in a large study population of more than one million individuals representing the entire Dutch population. This provides a comprehensive picture of the different components that are often examined separately. Another strength is the use of within-family analyses, which account for both observed and unobserved differences between families; in particular, this approach can help mitigate the influence of genetic factors. The counterfactual-based mediation analysis further complements these analyses by providing insight into the extent to which the pathway from parental healthy lifespan to offspring survival may operate through social mechanisms. A disadvantage is that SEP was less frequently available for women, meaning that the conclusions regarding women will need to be verified in future research; this remains challenging when studying individuals from middle age onward. Previous studies have addressed missing SEP data for women by imputing SEP based on that of their male partner or by using household-level SEP^83^. Although such approaches can improve data availability, they also introduce challenges related to the ecological fallacy^84^. We therefore chose to rely on individual-level SEP data instead. Another disadvantage concerns the causal evidence provided by the mediation analyses. Although we used a causal framework, the interpretation of these analyses partly relies on theoretical assumptions that are difficult to test^85^. Future research should therefore further evaluate these effects using, for example, natural experiments.

Taken together, our findings highlight that health, lifespan, and socioeconomic position are interconnected within and across generations, with SEP contributing to the familial clustering of healthy lifespan. Future research should clarify when in the lifecourse these intergenerational effects emerge, which parental health or socioeconomic factors trigger subsequent changes in offspring SEP and health, and how these processes unfold over time. Future research should build on this integrated family perspective by examining the social and biological mechanisms underlying these associations, including the role of partners and assortative mating. More comprehensive measures of SEP, such as wealth and occupation, could further clarify these pathways. Finally, causal approaches, including natural experiments, are needed to determine to what extent socioeconomic factors actively shape intergenerational health and lifespan.

## Methods

### Statistics Netherlands

In the Netherlands, two types of registers exist that were initiated in the early 1800s^86^. These are the civil registry, consisting of birth, marriage, and death certificates, and the population registers. The population registers initially started as local, family-oriented registers and later evolved to focus on individuals in the form of personal records. In 1994, all registers were digitized and, although registration still takes place at a regional level, the digital infrastructure is currently nationally organized within the Basic Registration of Persons (BRP), administered by the Government Agency for Identity Data (Dutch: RVIG).

Statistics Netherlands (Dutch: CBS) serves as a repository for all Dutch registers from 1994 onwards. On their secure server archives and datasets can be linked using the personal identification number (SOFI number from 1989 and BSN number from 2007) assigned to every Dutch citizen. In this study, we combine data from the population register, civil registry, education registers, tax registers, and family registers, of which the latter is based on both the civil and the population register.

### Family reconstruction

In the Dutch family registers, which contain over 27 million unique individuals, children are linked to parents through the civil registry and the population register. Statistics Netherlands (CBS) has linked children to parents in multiple ways, for example, using birth or marriage records which include parents’ names. The parent linkage was constructed for all individuals presented at the time of the implementation of the digital population registers in 1994 and is therefore available for all individuals alive in 1994 and later. Partners, married, registered and cohabiting, can be identified in the family registers through shared children or, if there are no shared children, through the household composition register.

### Study population

To ensure that left truncation does not affect the analyses and to guarantee the quality of the family reconstructions, we applied the following selection criteria to the parents (F1 generation) and offspring (F2 generation). 1) Each offspring must be present in the population registers, 2) both parents must be identified in the family registers and be present in the population registers, and 3) parents must be 72 years or older in 1994 so that they could have reached 100 years of age by the end of follow-up (1994–2022). Based on these criteria, two-generation family relationships were reconstructed: parents (F1; N=344,356), offspring (F2; N=543,193), and the partners of the offspring (F2; N=444,446) were identified, amounting to a total of 1,331,995 individuals (see Supplementary Figure 1).

The lifecourses of all parents, offspring, and partners were followed from 1994 until 2022, thereby providing 28 years of mortality follow-up data. We used tax records from 2011 and 2021 and the highest educational attainment in 2021.

### Socioeconomic position

Socioeconomic position is operationalized by individual income in 2011 and 2021 and is obtained from tax records. We used gross annual income and income percentile as provided by CBS. Income percentile represents the rank of a person in the complete income distribution of tax record year. Socioeconomic position was also operationalized by highest obtained educational level. Educational level was obtained on an 18-point scale from the education registers, ranging from lowest to highest education.

### Lifetables

In the Netherlands, population-based cohort lifetables are available from 1850 until 2022^87,88^. These lifetables contain, for each birth year and sex, an estimate of the hazard of dying between ages x and x + n (hx) based on yearly intervals (n=1) up to 99 years of age. Conditional cumulative hazards (Hx) and survival probabilities (Sx) can be derived using these hazards. In turn, we can determine to which sex and birth year based survival percentile each person of our study belonged to. For example: a person was born in 1876, was a female, and died at age 92. According to the lifetable information this person belonged to the top three percent survivors of her birth cohort, meaning that only two percent of the women born in 1876 reached a higher age. We used the lifetables to calculate the birth cohort and sex specific survival percentiles for all parents in the CBS data. This approach takes sex-specific differences in survival into account and protects against the effects of secular mortality trends over the last decades and enables comparisons across study populations^13,89^. The lifetables consider everyone of 100 years or above to be in the top 1% survivors hence, living parents of age 100 or beyond are considered right censored and in the top 1% survivors.

### Lifespan and longevity scores

We constructed several lifespan and longevity scores in both the parental and offspring generations (Supplementary Figure 1). In the parental generation, we computed the LRC score, the Mean Survival Percentile (MSP) score, the Cox Frailty (CF) score, the Family Longevity Beta Score (FLBS), and a threshold-based variant of the FLBS. The MSP and LRC scores are empirical scores and are calculated directly from the observed data. The other scores are based on random effects modeling for censored data. The offspring generation was divided into a training set by randomly selecting and excluding one individual per sibship, and a test set consisting of these randomly selected individuals. In the training set, the FLBS, CF score, and MSP score were constructed. In the offspring generation a confined set of scores was used compared to the parental generation. This had several reasons: First, the offspring generation mostly includes living individuals, making it inappropriate to compute the LRC-score as almost no persons reach the top 10% survivor threshold, and second, because of very large families and larger data than the parental generation, the computation time required for the FLBS score within the CBS environment was so extensive that it was not feasible to calculate it.

LRC score: The Longevity Relatives Count (LRC) score indicates the proportion of family members that reached the top 10% survivors of their own birth cohort (long-lived), weighted by the genetic distance between family members. For example, an LRC of 0.5 indicates 50% long-lived ancestors. The LRC score has been described in our previous work^27^ and can be calculated as follows:

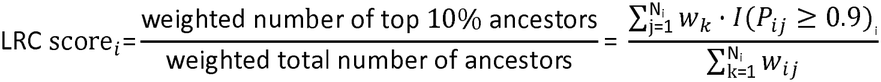

Where i refers to the individual for whom the score is built. k is an index referring to each family member of person i who are used to construct the score. N_i_ refers to the total number of family members of person i, P_k_ is the sex and birth year-specific survival percentile, based on lifetables, of family member k, and I(P_k_ ≥ 0.9) indicates if ancestor k belongs to the top 10% survivors. ∑*^Ni^_k_*_= 1_ *w_k_* is the weighted total number of ancestors of IP i. The kinship coefficients are used as weights w_k_.

### Mean Survival Percentile score

The Mean Survival Percentile (MSP) score summarizes the family-specific mean survival as represented by all family members for which the sex and birth year-specific survival percentiles have been derived from nation-wide lifetables. A higher score represents a higher mean family specific survival percentile. The MSP score is the mean observed survival percentile in the family and it can be calculated as follows:

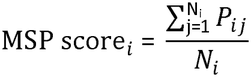

where *P_ij_* represents the sex and age-specific survival percentile of individual j in family i.

### Family Longevity Beta (threshold) Score

The Family Longevity Beta Score (FLBS) and the informed FLBS threshold score (iFLBS) are model-based scores based on beta random effect models for survival percentiles, adapted to deal with censored observations. Each family score is defined as the estimated family-specific random effect:

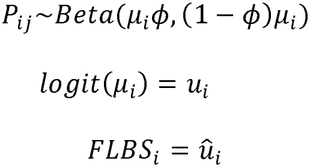

where *Y_ij_* denotes the survival percentile of individual j in family i, andis the precision parameter of the beta distribution. The term u_i_ is a family-specific random effect capturing deviation from the population mean survival level, assumed to be normally distributed. The FLBS is defined as the estimated random effect *û_i_*, with higher values indicating higher-than-expected familial survival. The FLBS is a lifespan score and represents the expected mean survival percentile in a family. The iFLBS introduced artificial left censoring to focus on familial aggregation beyond a certain survival percentile threshold, and it is hence a longevity score focusing on long lifespan aggregation. In this study we will fix the threshold at 90% percentile (iFLBS_0.9_).

### Cox Frailty score

The Cox Frailty (CF) score is a model-based score based on the estimated family-specific random effect from a Cox type random effect (frailty) model adjusted for sex and birth year. For comparison with the FLBS scores, the frailty was modeled using a Gaussian distribution for the random effects:

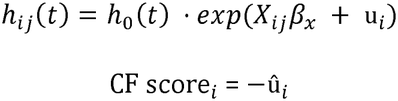

Where h??(t) is the hazard at time t for individual j in family i. h₀(t) represents the baseline hazard, X?? represents the vector of covariates for individual j in family i, including sex, birth year, and income. *β_x_* denotes the vector of fixed-effect regression coefficients corresponding to the covariates *X_ij_* . frailty *û* denotes the estimated frailty for family i and finally, CF scoreZ denotes the reversed frailty representing family survival advantage (higher score = better survival. We construct two versions of this score. One version where the score is only adjusted for birth year and sex and one version where the score is adjusted for birth year, sex and income.)

### Socioeconomic status scores

In addition to the survival and longevity scores, we constructed socioeconomic status scores based on both educational attainment and income in the complete offspring generation. These scores are referred to as sibling SEP scores. The scores were constructed using linear mixed models:

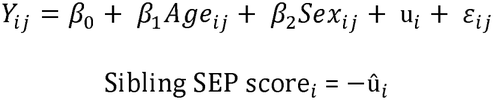

Where Y?? denotes the outcome value for individual j in family i, representing either income or educational attainment, β₀ denotes the fixed intercept, β₁ the fixed-effect coefficient for age, and β₂ the fixed-effect coefficient for sex. Age?? represents the age of individual j in family i while Sex?? represents the sex of individual j in family i. u? denotes the family-specific random effect, representing the deviation of family i from the population average after adjustment for age and sex. ε?? represents the individual-level residual error term and û? the estimated family random effect, representing the age and sex-adjusted family-level income or education score. u&#x1D506; ∼ *N* (0, σ^2^*_u_*) and ε&#x1D506;&#x1D506; ∼ *N* (0, σ^2^_ε_).

### Statistical analyses

Statistical analyses were conducted using R version 4.4.0. We reported 95% confidence intervals (CIs) and considered two-sided p-values statistically significant at the 5% level (α=0.05). Although the source data are derived from nationwide population registers, the analytical samples are restricted by study inclusion criteria and data availability. We report confidence intervals and p-values as measures of the precision of estimated model parameters and to facilitate comparison with previous studies.

### Survival analysis (Cox regression modeling)

Analyses 1-5 used the Cox proportional hazards models as specified in Equation (1). Age at death or last follow-up was used as the time scale and left-truncation was accounted for by including age at study inclusion as entry time. All models were adjusted for sex. The hazard function for individual j at time t is given by:

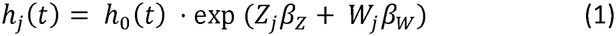

where *h_j_*(*t*) denotes the hazard function for individual j at time t, conditional on the covariates and *h_0_*(*t*) is the unspecified baseline hazard function. *z_j_* denote the exposure variable, *β_z_* is the corresponding regression coefficient, *W_j_* is the vector of covariates included for confounding adjustment and *β_w_* the vector of corresponding regression coefficients. For continuous exposures, linearity assumptions were graphically assessed using Martingale residuals and by assessing trends across quintile groups. In addition, when applicable, we accounted for family resemblance by using robust standard errors via the ‘cluster’ argument in the survival package. Moreover, when direct comparison of effect size was needed, exposures were z-scaled so that they have a mean of zero and a standard deviation of one. When applied, this is indicated in the Figure or Table as well as their legends. In addition, we conducted robustness checks in which income and education were both log-transformed and rank inverse normal (RIN) transformed.

Analysis 1: we examined associations between survival and longevity scores computed in the F1 generation and survival in F2 offspring using separate Cox models for each score: (1) MSP score, (2) CF score, (3) FLBS score, (4) threshold FLBS score, and (5) LRC score constructed in the F1 parent generation. All models were adjusted for sex.

Analysis 2: we examined the associations between survival and longevity scores computed in the F2 offspring training set and survival in the F2 offspring test set using separate Cox models for each score: (1) MSP score, (2) CF score, (3) FLBS score. All models were adjusted by sex.

Analysis 3: to examine how offspring SEP influences offspring survival, and whether siblings’ SEP is additively associated with survival we fitted separate Cox models in the train and test data as well as the full offspring generation. The main exposure set consists of (1) income 2011, (2) highest education, (3) sibling income score, and (4) sibling highest education score. All models were adjusted for sex.

Analysis 4: to examine whether the effect of complete offspring generation sibling CF score is attenuated after adjustment for income in 2021 or highest attained education, we fit a survival model including three variations of the sibling CF score (see Expression 1): (1) sibling CF score adjusted for birth year and sex (basic CF score), (2) sibling CF score adjusted for birth year, sex, and income in 2021 (income-adjusted CF score), and (3) sibling CF score adjusted for birth year, sex, and highest attained education (education-adjusted CF score).

Analysis 5: we examine whether the F2 partners of the offspring experience an increasing survival advantage with increasing CF scores of the offspring’s parents.

Analysis 6: to examine the association between within-family SEP differences and survival, we fit several family-stratified Cox-type survival models in the offspring generation, extending Expression (1):

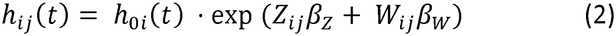

Where *h_ij_(t)* represents the Hazard function for individual j in family i at time t, conditional on covariates. *h*_0*i*_(*t*) Family-specific baseline hazard function for family i. The exposures considered were (1) income in 2011 and (2) highest attained education. This controls for all shared familial factors that are constant within families, including unobserved time-invariant genetic, socioeconomic, and environmental characteristics.

### Linear mixed modeling

Analyses 7-9 used the linear mixed models as specified in Equation (3). All models analyses were adjusted for age at study inclusion and sex:

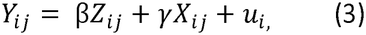

where *Y_ij_* represents the outcome variable. β is a vector of main regression coefficients of interest, representing the fixed effect of the variable Z. *γ* is a vector of regression coefficients for the fixed effects of possible confounders (*X*). The unobserved family-specific random effect *u_i_* was assumed to follow a normal distribution.

Analysis 7: We compare pension income in 2021 between all CBS individuals aged 90 and older compared to those younger than 90, and between individuals aged 100 and older compared to those younger than 100. Pension income is measured based on gross income in euros and as a gross income percentile relative to individuals of the same age and sex, as provided by the CBS. The fixed effect variables were: (1) 90 plus / 90 min and (2) 100 plus / 100 min.

Analysis 8: To examine the extent to which the survival/longevity scores constructed in the parent generation are associated with complete offspring generation income in 2021 and highest educational attainment, we fit a linear mixed model. The outcomes were: (1) income 2021 and (2) highest attained education and the fixed effect variables were: (1) LRC score (2) FLBS score, and (3) CF score.

Analysis 9: to examine the extent to which the survival/longevity scores constructed in the offspring training set are associated with offspring income in 2021 and highest educational attainment, we fit a linear mixed model. The outcomes were: (1) income 2021 and (2) highest attained education and the fixed effect variables were: (1) LRC score (2) FLBS score, and (3) CF score.

Analysis 10: we examine whether partners have higher educational attainment and income in 2021 with increasing CF scores of the offspring, constructed in the parental generation. The outcomes were: (1) partner educational attainment and (2) partner income in 2021 and the fixed-effect variables was offspring CF score constructed in the parental generation.

In analysis 8-10, education was measured on an 18 point scale. We conduct robustness checks where education is both RIN and log transformed. In addition, a robustness check has been done using ordinal logistic regression.

### Mediation analysis

Analysis 11: to examine the extent to which parental healthy aging, as measured by the CF score, contributes to higher offspring educational attainment and income, which in turn contribute to improved offspring survival, we triangulate Cox-type survival analysis with Accelerated Failure Time (AFT) based counterfactual mediation analysis.

The Cox-type models are fitted as follows (see Expression 1). We consider the following exposure variables: (1) parental CF score, (2) offspring income 2011, (3) offspring highest attained education. The exposure set variables are added across four sequential steps. Mediation effects are estimated using the delta coefficient method.

For the counterfactual mediation analysis, we use the mediation package in R. The package implements the natural effects mediation approach, which models what would occur if the exposure changed while the mediator is held at the level it would naturally attain under the alternative exposure condition. The mediate function requires both a mediator model and an outcome model as input:

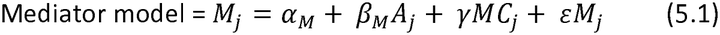

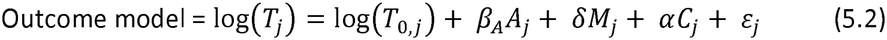

Mediator model: *M_j_* represents the mediators which are offspring income (2011) and offspring highest attained education. *A_j_* is the exposure (parental CF score), and *C_j_* is a vector of covariates (sex and age at inclusion in 1994). The parameters *β_M_* describe the effects of the exposure on the mediators, and γ*<u>_M_</u>* captures the effects of covariates on the mediators. *α_M_* is an intercept term, and *εM_j_* represents unexplained variation in the mediators. Outcome model: *T_j_* is the survival time for individual j, modelled using an accelerated failure time specification on the log scale. *T*_0,j_ represents baseline survival time and follows a lognormal distribution, capturing unobserved heterogeneity in survival. *A_j_* is the exposure, *M_j_* is the mediator vector (income and education), and *C_j_* is the covariate vector. The parameters *β_A_* represent the direct effect of the exposure on log-survival time, *δ* represents the effects of the mediators on survival, and *α* captures covariate effects. *ε_j_* is the error term representing unexplained variation in survival time.

## Ethical regulations

This study was conducted with pseudonymized administrative register data provided by Statistics Netherlands (CBS). All analyses were performed within the secure CBS Remote Access environment in accordance with applicable Dutch privacy legislation and CBS data protection regulations. Researchers had no access to directly identifying personal information. Results were subject to CBS disclosure control procedures before release.

## Data availability

The individual-level data used in this study were obtained from Statistics Netherlands (CBS) and are not publicly available due to privacy and legal restrictions. Researchers affiliated with authorized institutions may apply for access to the underlying microdata through the CBS Microdata Services under the applicable access conditions. Further information on data access procedures is available through Statistics Netherlands (www.cbs.nl/microdata).

## Code availability

The statistical analyses were performed using R (version 4.4.0) within the secure Statistics Netherlands (CBS) Remote Access environment. The analysis code is available from the corresponding author upon reasonable request, subject to applicable CBS regulations.

## Acknowledgments

This study was conducted using microdata made available by Statistics Netherlands (CBS). The authors acknowledge Statistics Netherlands for providing access to the administrative register data used in this research.

Niels van den Berg and Ingrid van Dijk were supported by the Swedish Foundation for the Humanities and Social Sciences (Riksbankens Jubileumfond, RJ) through the research project “An Age Old Advantage?” (P21-0139). Niels van den Berg was additionally supported by the Dutch Research Council (NWO) through a Veni grant (2024), “Spousal Survival Advantage by Marrying into Longevity Enriched Families (SAME),” and by ZonMw through the Open Competition grant (2021), “Socio-genetic Mechanisms Underlying Familial Longevity and the Protection from (Multi)morbidity,” awarded jointly with Prof. Eline Slagboom, Prof. Dorret Boomsma and Prof. Monique Verschuren.

## Author contributions

NvB: Conceptualization, Methodology, Data Curation, Formal Analysis, Visualization, Writing - Original Draft. IKvD: Conceptualization, Methodology, Interpretation of Results, Writing - Review & Editing. MRG: Methodology, Statistical Supervision, Interpretation of Results, Writing - Review & Editing. DB: Interpretation of Results, Writing - Review & Editing. All authors reviewed and approved the final manuscript.

## References

1. Barnett, K. et al. Epidemiology of multimorbidity and implications for health care, research, and medical education: a cross-sectional study. The Lancet 380, 37–43 (2012).

2. Oeppen, J. & Vaupel, J. W. Broken Limits to Life Expectancy. Science (1979). 296, 1029–1031 (2002).

3. Wang, H. et al. Global age-sex-specific fertility, mortality, healthy life expectancy (HALE), and population estimates in 204 countries and territories, 1950–2019: a comprehensive demographic analysis for the Global Burden of Disease Study 2019. The Lancet 396, 1160–1203 (2020).

4. van Raalte, A. A. et al. More variation in lifespan in lower educated groups: evidence from 10 European countries. Int. J. Epidemiol. 40, 1703–1714 (2011).

5. Mackenbach, J. P. et al. Changes in mortality inequalities over two decades: register based study of European countries. BMJ i1732 (2016) doi:10.1136/bmj.i1732.

6. van Raalte, A. A., Sasson, I. & Martikainen, P. The case for monitoring life-span inequality. Science (1979). 362, 1002–1004 (2018).

7. Pallesen, A. V. J., Mierau, J. O., Christensen, F. K. & Mortensen, L. H. Educational and income inequalities across diseases in Denmark: a register-based cohort study. Lancet Public Health 9, e916–e924 (2024).

8. Naghavi, M. et al. Global burden of 292 causes of death in 204 countries and territories and 660 subnational locations, 1990–2023: a systematic analysis for the Global Burden of Disease Study 2023. The Lancet 406, 1811–1872 (2025).

9. Statistics Netherlands. Bovenaan welvaartsladder bijna 25 jaar langer in goede gezondheid. https://www.cbs.nl/nl-nl/nieuws/2022/51/bovenaan-welvaartsladder-bijna-25-jaar-langer-in-goede-gezondheid (2022).

10. van den Berg, N., et al. Longevity defined as top 10% survivors and beyond is transmitted as a quantitative genetic trait. Nat. Commun. 10, 35 (2019).

11. van den Berg, N., Rodríguez-Girondo, M., van Dijk, I. K., Slagboom, P. E. & Beekman, M. Increasing number of long-lived ancestors marks a decade of healthspan extension and healthier metabolomics profiles. Nat. Commun. 14, 4518 (2023).

12. van Dijk, I. K. & van den Berg, N. An age-old advantage: Evidence for a consistent survival advantage for children of long-lived parents in Sweden 1880-2015. 10.31235/osf.io/t8e62 (2024) doi:10.31235/osf.io/t8e62.

13. van den Berg, N., Beekman, M., Smith, K. R., Janssens, A. & Slagboom, P. E. Historical demography and longevity genetics: Back to the future. Ageing Res. Rev. 38, 28–39 (2017).

14. Akimova, E. T. et al. When children shape their families: Evocative effects analysis of 40,000 trios from the Norwegian Mother, Father and Child Cohort Study. Proceedings of the National Academy of Sciences 123, (2026).

15. van Dijk, I. K. Early-life mortality clustering in families: A literature review. Popul. Stud. (NY). 73, 79–99 (2019).

16. van dijk, I. K. & Mandemakers, K. Like mother, like daughter. Intergenerational transmission of infant mortality clustering in Zeeland, the Netherlands, 1833-1912. Hist. Life Course Stud. 1–26 (2018).

17. Balaj, M. et al. Parental education and inequalities in child mortality: a global systematic review and meta-analysis. The Lancet 398, 608–620 (2021).

18. Houweling, T. A. J. & Grünberger, I. Intergenerational transmission of health inequalities: research agenda for a life course approach to socioeconomic inequalities in health. J. Epidemiol. Community Health (1978). 78, 650–653 (2024).

19. McCartney, G., Collins, C. & Mackenzie, M. What (or who) causes health inequalities: Theories, evidence and implications? Health Policy (New. York). 113, 221–227 (2013).

20. Harris, K. M. & Schorpp, K. M. Integrating Biomarkers in Social Stratification and Health Research. Annu. Rev. Sociol. 44, 361–386 (2018).

21. https://www.who.int/publications/i/item/9789241500852.

22. Stringhini, S. Association of Socioeconomic Position With Health Behaviors and Mortality. JAMA 303, 1159 (2010).

23. Akimova, E. T., Wolfram, T., Ding, X., Tropf, F. C. & Mills, M. C. Polygenic prediction of occupational status GWAS elucidates genetic and environmental interplay in intergenerational transmission, careers and health in UK Biobank. Nat. Hum. Behav. 10.1038/s41562-024-02076-3 (2024) doi:10.1038/s41562-024-02076-3.

24. Li, J. et al. Mortality after Parental Death in Childhood: A Nationwide Cohort Study from Three Nordic Countries. PLoS Med. 11, e1001679 (2014).

25. van Dijk, I. K., Janssens, A. & Smith, K. R. The Long Harm of Childhood: Childhood Exposure to Mortality and Subsequent Risk of Adult Mortality in Utah and The Netherlands. European Journal of Population 35, 851–871 (2019).

26. Sant’ Anna Barbosa Ferreira, P., et al. Low genetic risk for coronary artery disease underlies multigenerational longevity and healthy aging. Geroscience 10.1007/s11357-026-02272-1 (2026) doi:10.1007/s11357-026-02272-1.

27. van den Berg, N., et al. Longevity Relatives Count score identifies heritable longevity carriers and suggests case improvement in genetic studies. Aging Cell 19, 1–15 (2020).

28. Mortensen, L. H. & Torssander, J. Family of origin and educational inequalities in mortality: Results from 1.7 million Swedish siblings. SSM Popul. Health 3, 192–200 (2017).

29. Rivillas-García, J. C. et al. The intergenerational effects of low parental socio-economic position on cardiometabolic and inflammatory outcomes: A systematic review and meta-analysis. Eur. J. Clin. Invest. 56, (2026).

30. Gardner, J. & Oswald, A. J. Money and mental wellbeing: A longitudinal study of medium-sized lottery wins. J. Health Econ. 26, 49–60 (2007).

31. Costello, E. J., Erkanli, A., Copeland, W. & Angold, A. Association of family income supplements in adolescence with development of psychiatric and substance use disorders in adulthood among an American Indian population. JAMA 303, 1954–60 (2010).

32. Costello, E. J., Compton, S. N., Keeler, G. & Angold, A. Relationships Between Poverty and Psychopathology. JAMA 290, 2023 (2003).

33. Kuruczova, D., Klanova, J., Jarkovsky, J., Pikhart, H. & Bienertova-Vasku, J. Socioeconomic characteristics, family structure and trajectories of children’s psychosocial problems in a period of social transition. PLoS One 15, e0234074 (2020).

34. Chetty, R., Hendren, N., Kline, P. & Saez, E. Where is the land of Opportunity? The Geography of Intergenerational Mobility in the United States *. Q. J. Econ. 129, 1553– 1623 (2014).

35. Mourits, R. J. et al. Intergenerational transmission of longevity is not affected by other familial factors: evidence from 16,905 Dutch families from Zeeland, 1812-1962. The History of the Family 25, 484–526 (2020).

36. Vågerö, D., Aronsson, V. & Modin, B. Why is parental lifespan linked to children’s chances of reaching a high age? A transgenerational hypothesis. SSM Popul. Health 4, 45–54 (2018).

37. Lenhart, O. The effects of health shocks on labor market outcomes: evidence from UK panel data. The European Journal of Health Economics 20, 83–98 (2019).

38. Khan, I. et al. Economic Impact of Cancer Diagnosis on Employment, Wages and Intent to Return to Work. Dela. J. Public Health 9, 54–56 (2023).

39. Karbownik, K. & Wray, A. Educational, Labor-Market and Intergenerational Consequences of Poor Childhood Health. (2019) doi:10.3386/w26368.

40. Harrison, S. et al. The causal effects of health conditions and risk factors on social and socioeconomic outcomes: Mendelian randomization in UK Biobank. Int. J. Epidemiol. 49, 1661–1681 (2020).

41. Bratti, M. & Mendola, M. Parental health and child schooling. J. Health Econ. 35, 94– 108 (2014).

42. Andersen, S. L., Sebastiani, P., Dworkis, D. a., Feldman, L. & Perls, T. T. Health Span Approximates Life Span Among Many Supercentenarians: Compression of Morbidity at the Approximate Limit of Life Span. J. Gerontol. A Biol. Sci. Med. Sci. 67A, 395–405 (2012).

43. Zhang, Y., Ebeling, M., Schmidt-Mende, K., Drefahl, S. & Modig, K. Slowing disease accumulation but persistent complexity: population-level multimorbidity dynamics in old age. Age Ageing 55, (2026).

44. Bengtsson, T., Dribe, M. & Helgertz, J. When Did the Health Gradient Emerge? Social Class and Adult Mortality in Southern Sweden, 1813-2015. Demography 57, 953–977 (2020).

45. Van Leeuwen, M. H. D., Maas, I. & Miles, A. Creating a Historical International Standard Classification of Occupations An Exercise in Multinational Interdisciplinary Cooperation. Historical Methods: A Journal of Quantitative and Interdisciplinary History 37, 186–197 (2004).

46. Rodriguez-Girondo, M., Berg, N. van den & Hof, M. H. A Beta Regression Framework with Intentional Left-Censoring for Quantifying Familial Longevity. Preprint at 10.64898/2026.01.13.26343996 (2026).

47. Clayton, D. & Cuzick, J. Multivariate Generalizations of the Proportional Hazards Model. J. R. Stat. Soc. Ser. A 148, 82 (1985).

48. Rodríguez-Girondo, M., van den Berg, N., Hof, M. H., Beekman, M. & Slagboom, E. Improved selection of participants in genetic longevity studies: family scores revisited. BMC Med. Res. Methodol. 21, 7 (2021).

49. Kendler, K. S., Ohlsson, H., Sundquist, J. & Sundquist, K. Family Genetic Risk Scores and the Genetic Architecture of Major Affective and Psychotic Disorders in a Swedish National Sample. JAMA Psychiatry 78, 735 (2021).

50. Henderson, C. R. Best linear unbiased estimation and prediction under a selection model. Biometrics 31, 423–47 (1975).

51. Ahlqvist, V. H. et al. Moving beyond risk ratios in sibling analysis: estimating clinically useful measures from family-based analysis. Preprint at 10.1101/2025.05.16.25327702 (2025).

52. Brumpton, B. et al. Avoiding dynastic, assortative mating, and population stratification biases in Mendelian randomization through within-family analyses. Nat. Commun. 11, 3519 (2020).

53. Richmond, R. C., Al-Amin, A., Smith, G. D. & Relton, C. L. Approaches for drawing causal inferences from epidemiological birth cohorts: a review. Early Hum. Dev. 90, 769–80 (2014).

54. Lahey, B. B. & D’Onofrio, B. M. All in the Family: Comparing Siblings to Test Causal Hypotheses Regarding Environmental Influences on Behavior. Curr. Dir. Psychol. Sci. 19, 319–323 (2010).

55. Whitcomb, B. W. & Naimi, A. I. Defining, Quantifying, and Interpreting ‘Noncollapsibility’ in Epidemiologic Studies of Measures of ‘Effect’. Am. J. Epidemiol. 190, 697–700 (2021).

56. Burgess, S. Estimating and contextualizing the attenuation of odds ratios due to non collapsibility. Commun. Stat. Theory Methods 46, 786–804 (2017).

57. Gail, M. H., Wieand, S. & Piantadosi, S. Biased estimates of treatment effect in randomized experiments with nonlinear regressions and omitted covariates. Biometrika 71, 431–444 (1984).

58. Martinussen, T. & Vansteelandt, S. On collapsibility and confounding bias in Cox and Aalen regression models. Lifetime Data Anal. 19, 279–296 (2013).

59. Fritzell, J. & Fors, S. Health inequalities in the Nordic countries: A comparative overview and update. J. Intern. Med. 298, 591–603 (2025).

60. Galobardes, B., Shaw, M., Lawlor, D. A., Lynch, J. W. & Davey Smith, G. Indicators of socioeconomic position (part 1). J. Epidemiol. Community Health (1978). 60, 7–12 (2006).

61. Galobardes, B., Shaw, M., Lawlor, D. A., Lynch, J. W. & Davey Smith, G. Indicators of socioeconomic position (part 2). J. Epidemiol. Community Health (1978). 60, 95–101 (2006).

62. Barakat, C. & Konstantinidis, T. A Review of the Relationship between Socioeconomic Status Change and Health. Int. J. Environ. Res. Public Health 20, (2023).

63. Lago, S. et al. Socioeconomic status, health inequalities and non-communicable diseases: a systematic review. J. Public Health (Bangkok). 26, 1–14 (2018).

64. Sozmen, K. & Unal, B. Socioeconomic Inequalities in Non-Communicable Diseases and Self Assessed Health in Turkey. Iran. J. Public Health 43, 736–48 (2014).

65. Anstreicher, G. & Venator, J. To Grandmother’s House We Go: Informal Childcare and Female Labor Mobility. Int. Econ. Rev. (Philadelphia). 67, 1043–1068 (2026).

66. Jensen, M. F. & Zhang, N. Effects of Parental Death on Labor Market Outcomes. American Economic Review 116, 1811–1836 (2026).

67. Christensen, K., Johnson, T. E. & Vaupel, J. W. The quest for genetic determinants of human longevity: challenges and insights. Nat. Rev. Genet. 7, 436–48 (2006).

68. Pedersen, J. K. et al. The Survival of Spouses Marrying Into Longevity-Enriched Families. J. Gerontol. A Biol. Sci. Med. Sci. 72, 109–114 (2017).

69. Netra, S. et al. Familial healthy aging and longevity: the role of spouses. BMC Med. 24, 355 (2026).

70. Willemsen, G., Vink, J. M. & Boomsma, D. I. Assortative mating may explain spouses’ risk of same disease. BMJ 326, 396 (2003).

71. Hippisley-Cox, J., Coupland, C., Pringle, M., Crown, N. & Hammersley, V. Married couples’ risk of same disease: Cross sectional study. Br. Med. J. 325, 636–638 (2002).

72. Robinson, M. R. et al. Genetic evidence of assortative mating in humans. Nat. Hum. Behav. 1, (2017).

73. Torssander, J., Moustgaard, H., Peltonen, R., Kilpi, F. & Martikainen, P. Partner resources and incidence and survival in two major causes of death. SSM Popul. Health 4, 271–279 (2018).

74. Jackson, S. E., Steptoe, A. & Wardle, J. The influence of Partner’s behavior on health behavior change: The English longitudinal study of Ageing. JAMA Intern. Med. 175, 385–392 (2015).

75. Sunde, H. F., Eilertsen, E. M. & Torvik, F. A. Understanding indirect assortative mating and its intergenerational consequences for educational attainment. Nat. Commun. 16, 5264 (2025).

76. Galobardes, B., Lynch, J. & Smith, G. D. Measuring socioeconomic position in health research. Br. Med. Bull. 81–82, 21–37 (2007).

77. Geyer, S., Hemström, O., Peter, R. & Vågerö, D. Education, income, and occupational class cannot be used interchangeably in social epidemiology. Empirical evidence against a common practice. J. Epidemiol. Community Health (1978). 60, 804–10 (2006).

78. Knoef, M. et al. Measuring retirement savings adequacy: developing a multi-pillar approach in the Netherlands. J. Pension Econ. Financ. 15, 55–89 (2016).

79. Metselaar, L., Zwaneveld, P. & van Ewijk, C. Reforming Occupational Pensions in the Netherlands: Contract and Intergenerational Aspects. Economist (Leiden). 170, 7–36 (2022).

80. Simonse, O. et al. Mind the Gap: Risk and Buffer Factors Predicting Pension Adequacy in The Netherlands. (2026).

81. https://vakbondshistorie.nl/dossiers/vrouwen-aan-werk/.

82. Leyenaar, M. H. From Pioneers to Players: Women in the Netherlands. https://hdl.handle.net/2066/78357 (2009).

83. Goldthorpe, J. H. Women and Class Analysis: In Defence of the Conventional View. Sociology 17, 465–488 (1983).

84. Robinson, W. Ecological Correlations and the Behavior of Individuals*. Int. J. Epidemiol. 38, 337–341 (2009).

85. Dickerman, B. A. & Hernán, M. A. Counterfactual prediction is not only for causal inference. Eur. J. Epidemiol. 35, 615–617 (2020).

86. van den Berg, N., et al. Families in comparison: An individual-level comparison of life-course and family reconstructions between population and vital event registers. Popul. Stud. (NY). 75, 91–110 (2021).

87. Van Der Meulen, A. Life Tables and Survival Analysis. (2012).

88. Carolina, T., Uijvenhoven, L. & van der Laan, J. Overlevingstafels en longitudinale analyse. CBS 1–25 (2009).

89. Sebastiani, P., Nussbaum, L., Andersen, S. L., Black, M. J. & Perls, T. T. Increasing Sibling Relative Risk of Survival to Older and Older Ages and the Importance of Precise Definitions of “Aging,” “Life Span,” and “Longevity”. J. Gerontol. A Biol. Sci. Med. Sci. 71, 340–346 (2016).

